# The Wrist or the Hip? How Accelerometer Wear Location Affects Physical Activity Measurement in Children

**DOI:** 10.64898/2026.12.04.26369640

**Authors:** Alice Porter, Roger Morbey, Elin Cawley, Nathan P Dawkins, Lydia Emm-Collison, Sarah Dance, Abi Howard, Antoinette Kalambo, Simona Kent-Saisch, Tom Reid, David R Lubans, Michael Beets, Danielle House, Russell Jago, Ruth Salway

## Abstract

**Objectives:** To compare physical activity estimates from wrist- and hip-worn accelerometers among free-living 8-10 year-old children, and to explore how differences are attributable to wear time, processing algorithms or movement classification.

**Methods:** A cross-sectional observational study, recruiting 111 children (59 boys) from three primary schools in England. Children wore an Axivity AX3 wrist accelerometer and an ActiGraph wGT3X-BT hip accelerometer concurrently for seven days and completed a questionnaire on accelerometer wearability. Physical activity was estimated using common wrist and hip processing algorithms. Differences in moderate-to-vigorous physical activity (MVPA) attributable to wear time, processing algorithms and movement classification were modelled using linear regression.

**Results:** At least one valid daily accelerometer measurement was recorded by 101 children. Wrist-worn accelerometers were preferred by pupils, generated more daily measurements (536 vs 515), and were worn 214.5 minutes longer per day than hip-worn accelerometers. Mean MVPA was 34.9 minutes/day higher for wrist- (76.7) than hip-worn (41.8) accelerometers. Modelling suggested 40% of this difference was attributable to wear time, 8% to processing algorithms and 52% to movement classification across physical activity thresholds. The guidelines of an average of 60-minutes of MVPA per day were met by 67% of children using wrist-derived estimates versus 20% using hip-derived estimates.

**Conclusion:** Wrist-worn accelerometers achieved greater compliance, data availability, and produced higher MVPA estimates than hip-worn accelerometers. Differences were primarily attributed to longer wear time and differences in movement classification. Physical activity estimates from different accelerometer wear locations are not directly comparable and should be interpreted cautiously when comparing studies.

**KEY MESSAGES:** *What is already known on this topic:* Wrist-worn accelerometers are replacing hip-worn accelerometers as the preferred method of measuring physical activity because they can be worn all day and are preferred by users. Previous studies have found moderate correlation between hip and wrist-worn measurements, with moderate-to-vigorous physical activity (MVPA) being higher for wrist-worn.

*What this study adds:* Our study shows that MVPA measurements from wrist-worn accelerometers are higher than hip-worn because they are worn by participants for longer and because they classify light and moderate physical activity differently. We have also found differences in light intensity physical activity and sedentary time due to differences in processing algorithms and classifications between the two accelerometers.

*How this study might affect research, practice or policy:* Studies using hip-worn accelerometers will provide different estimates for MVPA than studies using wrist-worn accelerometers with 24-hour movement protocols. Furthermore, these differences may be greater when considering other movement behaviours, e.g. sedentary time. Therefore, studies to set and assess physical activity guidelines need to specify protocols for accelerometer wear locations.

## INTRODUCTION

Physical activity is associated with improved physical and mental health among children (1, 2). Although UK Chief Medical Officers and World Health Organization guidelines recommend a daily average of at least 60 minutes of moderate-to-vigorous physical activity (MVPA) (3, 4) for children, evidence from England indicates that most school-aged children do not achieve this (5). Schools provide an important setting for promoting physical activity because they offer opportunities to deliver interventions at scale (6). Robust evaluations of school interventions depend on accurate measurement of children’s physical activity (7).

Historically, hip-worn accelerometers have been used for measuring physical activity in children (8). Recent advances in wearable technology and data processing have increased adoption of wrist-worn accelerometers, which have better wear compliance and data completeness, while making 24-hour wear protocols feasible (9, 10). However, differences in wear compliance, data processing algorithms and accelerometer wear location may mean that physical activity estimates are not directly comparable (11). To facilitate interpretation across older studies, it is important to establish how estimates derived from wrist- and hip-worn accelerometers compare.

Previous studies comparing different brands of wrist- and hip-worn accelerometers, including GENEActiv, ActiGraph and Axivity, have reported mixed findings (12–16). Among adults in both laboratory and free-living settings, moderate correlations have been observed between wrist- and hip-worn ActiGraph accelerometers for activity counts, with more substantial differences for MVPA (12, 13, 15). Studies in free-living settings have generally demonstrated stronger agreement between GENEActiv wrist- and ActiGraph GT3X+ hip-worn accelerometers for MVPA estimates among adolescents (16). In younger children, laboratory studies have found systematic differences in raw acceleration and activity intensity, with wrist-worn accelerometers typically recording higher acceleration values than hip-worn accelerometers for both GENEActiv and ActiGraph brands (14). Few studies have directly compared wrist- and hip-worn accelerometers in primary school-aged children (4-11 years) in free-living settings. One study (10), reported higher wear compliance and 1.4 hours more average daily wear time for wrist-worn GENEActiv versus hip-worn ActiGraph GT3X+ accelerometers among 9-10 year-olds. Agreement between physical activity estimates was limited, with wrist-worn devices estimating, on average, 41.8 minutes per day more MVPA than hip-worn. However, it was not clear why these differences were observed.

Differences in wear time may be due to wear compliance, study protocols or processing algorithms. Protocols for hip-worn accelerometers usually advise removing at night, during contact sports, swimming and when bathing. Consequently, older processing algorithms estimate wear time based on when movement is detected. By contrast, wrist-worn accelerometers can be worn 24 hours a day, therefore newer processing algorithms, such as GGIR (17), estimate sleep periods as well as wear time and if accelerometers are temporarily removed, missing movement data are interpolated. The classification of movement into sedentary, light or MVPA (Supplementary Figure 1) may be affected by how acceleration is measured (vertical vs triaxial accelerometers) and by wear location on the body, as some activities like cycling or walking with a bag, result in more movement at either the hip or wrist. Classification also depends on the cut-points used by processing algorithms (18). Understanding how the combination of wear time, algorithms and movement classification affect accelerometer measurements is key to interpreting differences between studies.

The aim of this study was to compare hip and wrist data collected from Year 4 and 5 (8-10 years) children under free-living conditions, with a secondary aim of exploring child preferences for accelerometers. We estimated how differences in daily movement behaviours were attributed to wear time, processing algorithms or movement classification. We also considered the impact on study estimates for MVPA and adherence to guidelines for minimum MVPA, comparing typical hip- and wrist-worn protocols. Finally, we suggest a simple “rule of thumb” for comparing MVPA results across studies and apply this to estimates from a previous study (19).

## METHODS

### Study design

We conducted a cross-sectional observational study, comparing estimates of daily movement behaviours between hip- and wrist-worn accelerometers among Year 4 and 5 (age 8-10 years) primary school children in England. We obtained ethical approval from the University of Bristol Faculty of Health Sciences Research Ethics Committee (REF: 29354-05/03/2026). Written informed parental consent was collected for all participating children (20). The study protocol was published on the Open Science Framework (https://osf.io/h4bfx/files/9nxak).

Eligible primary schools that had taken part in a previous survey informing the development of the PASSPORT intervention (21, 22, 23) were invited via email. Three primary schools in the wider Bristol area in Southwest England were recruited in June 2026 and signed a school-study agreement form. All pupils in Years 4 and 5 were eligible to take part. Schools, parents and children were informed they could withdraw from the study at any point, without giving reason. Children received a small gift for their participation. Schools received £200, a bespoke poster of the research findings, and a researcher-led educational workshop for Year 4 and 5 children. We determined that a minimum sample of 60-84 children would be sufficient to estimate the difference in average weekday MVPA between the two accelerometers to within 3-5 minutes (a difference likely to have a meaningful health impact (24)), with 80% power at a 5% significance level, assuming a standard deviation of 22 minutes, and a correlation of 0.6, reflecting that both accelerometers are measuring the same activity (25).

### Data

Wrist- and hip-worn accelerometers were distributed to consented children during June/July 2026 with verbal and written wearing instructions. Children were instructed to wear both accelerometers for seven days, with wrist-worn accelerometers worn 24 hours a day and hip-worn accelerometers during waking hours only and not in water or during contact sports. On accelerometer collection, the research team administered a short child questionnaire (https://osf.io/h4bfx/files/9nxak) rating accelerometer preference and the ease of wear, comfort, ease of remembering, and burden on 5-point Likert scales.

The primary outcome was daily minutes spent in MVPA, with sedentary and light activity as secondary outcomes. Children wore Axivity AX3 (Axivity Ltd, Newcastle, UK), accelerometers on their non-dominant wrist and Actigraph wGT3X-BT (ActiGraph LLC, Pensacola, FL, USA) accelerometers on their right hip. The accelerometers were initialised to collect data at 100Hz with a dynamic range of ±8*g*. Actigraph wGT3X-BT hip-worn accelerometer data were downloaded using the ActiLife software version 7. We used an open-source R script (26), which produces comparable results to Kinesoft processing, hereafter called the ‘hip algorithm’. Activity was recorded in 10 second epochs and categorised as sedentary, light, moderate-to-vigorous activity, using Evenson population-specific cut points for children (27). AX3 wrist-worn accelerometer data were downloaded using the OmGui software (Version 1.0.0.45, Open Movement, Newcastle, UK) and processed using the GGIR package in R, version 3.39 (17). Intensities were classified into sedentary, light, moderate and vigorous physical activity using Hildebrand cut points for GENEActiv (14, 28) for the non-dominant wrist, which have been validated in children aged 7-11 years, and are comparable to AX3/6 accelerometers (29).

We calculated ‘estimated wear time’ for each software algorithm (distinct from actual wear time, which was not directly measured), with a minimum of two hours daily estimated wear time required for inclusion. Where the GGIR algorithm failed to identify sleep onset, measurements resulted in unfeasibly long sedentary time, e.g. 20 hours in a day. Therefore, a minimum estimated sleep period of six hours was imposed, reclassifying sedentary time as time asleep (we use the term sedentary for both algorithms whilst GGIR documentation refers to time inactive). For comparison, a second extract of the hip data was created, using the GGIR algorithm.

Where daily measurements were aggregated to provide pupil averages over the week for both accelerometers, only measurements with a minimum of 500 minutes were included, in line with previous studies (30). Weekday averages were included if at least two valid weekdays were available.

### Patient and Public Involvement

Public involvement informed recruitment and dissemination strategies, through informal meetings with school staff, parents and pupils. Recruitment materials and the child questionnaire were shared with two primary school staff and subsequently refined to improve clarity and accessibility in response to their feedback.

### Data analysis

We reported data provision by accelerometer type. We compared the wearability of the accelerometers by calculating the mean Likert score from four pupil questionnaire questions and assessed overall preference by averaging the other three preference questions.

We used linear regression to model estimated differences due to wear time, processing algorithms and movement classification between the two accelerometers using the following predictive variables (full details in Supplementary Table 1):

- **Wear time**: difference in estimated wear time between hip and wrist accelerometers using the GGIR algorithm only.
- **Processing algorithm**: difference in sedentary-to-vigorous physical activity between hip and GGIR algorithms using hip accelerometers only.
- **Movement classification**: cumulative movement behaviours as the difference in ratios of adjacent movement categories between hip and wrist accelerometers using their respective algorithms.

We compared estimated mean daily MVPA from the two accelerometers using a Bland-Altman plot (31). Finally, we compared our results to hip-worn data on 8-9 year olds from a previous study, B-PROACT1V (19, 30). Using the Bland-Altman plot and MVPA model we derived a simple ‘rule of thumb’ to convert hip MVPA into wrist MVPA and applied it to the individual B-PROACT1V data to estimate mean MVPA and percentage of pupils meeting physical activity guidelines, had wrist accelerometers had been used. All analysis was conducted in R, version 4.6.1 (32).

## RESULTS

We recruited 111 pupils, of whom 101 (91%) answered questions on wearability (**Table 1**), and provided at least one valid daily accelerometer measurement from at least one accelerometer (**Table 2**). Pupil demographics are summarised in Supplementary Table 2. Hip accelerometers provided 515 measurements of daily data and wrist accelerometers provided 536, using their respective algorithms. Although most pupils wore both accelerometers for >500 minutes at least once, only 41 pupils (37%) wore hip accelerometers for at least two weekdays to estimate average daily weekday MVPA, versus 73 (66%) for wrist accelerometers (**Table 2**).

**Table 1.** Pupil questionnaire results on wearability. N=101.

|  | Hip |  | Wrist |  |
|  | mean<sup>*1*</sup> | 95% CI<sup>*2*</sup> | mean<sup>*1*</sup> | 95% CI<sup>*2*</sup> |
|---|---|---|---|---|
| Ease<sup>*3*</sup> | 3.9 | {3.7, 4.1} | 3.9 | {3.7, 4.1} |
| Comfort<sup>*4*</sup> | 3.6 | {3.3, 3.8} | 3.4 | {3.2, 3.6} |
| Rememberability<sup>*5*</sup> | 3.5 | {3.3, 3.8} | 4.2 | {4, 4.4} |
| Getting in the way<sup>*6*</sup> | 3.6 | {3.3, 3.8} | 3.9 | {3.6, 4.1} |

<sup>*1*</sup> Likert Score (1-5) (1 = very bad, 5 = very good)
<sup>*2*</sup> CI = confidence interval
<sup>*3*</sup> How easy was it wear the tracker for the week?
<sup>*4*</sup> How comfortable was the tracker?
<sup>*5*</sup> How easy was it to remember to wear the tracker every day?
<sup>*6*</sup> How much did the tracker get in the way of you doing your everyday activities?

**Table 2.** Differences in estimated wear time between accelerometers and algorithms.

|  | Hip-worn | Difference between algorithms using hip data | Hip-worn | Difference, between hip and wrist using GGIR algorithm | Wrist-worn |
|  | Hip algorithm |  | GGIR algorithm |  | GGIR algorithm |
|---|---|---|---|---|---|
| Number of daily measurements (days per pupil) | 515<br>(5.1) | 93 | 422<br>(4.4) | 114 | 536<br>(5.6) |
| Number of measurements where estimated time asleep is under six hours | NA | NA | 76 | -13 | 63 |
| Pupils with at least one measurement (% of recruited, N=111) | 101<br>(91) | 6<br>(5.4) | 95<br>(85.6) | 0<br>(0) | 95<br>(85.6) |
| Mean estimated wear time, minutes (lower and upper quartiles) | 601.0<br>(457.1, 774.1) | -36.2<br>(-69.5, -0.7) | 673.9<br>(526.2, 814.5) | 214.5<br>(66.1, 346.1) | 868.9<br>(811.5, 985.8) |
| Number of measurements with estimated wear time over 500 minutes (%) | 351<br>(68) | 15<br>(16) | 336<br>(80) | 159<br>(140) | 495<br>(92) |
| Pupils with at least one measurement over 500 minutes (%) | 93<br>(84) | 3<br>(3) | 90<br>(81) | 2<br>(2) | 92<br>(83) |
| Number of pupils with at least two weekday and one weekend measurement over 500 minutes. (%) | 41<br>(37) | -6<br>(-5) | 47<br>(42) | 26<br>(23) | 73<br>(66) |

Across three questions, 21 pupils preferred the hip accelerometers, 41 the wrist and 49 expressed no preference. There was no difference in ease or comfort, but pupils found wrist accelerometers easier to remember and hip accelerometers more likely to ‘get in the way’ (Table 1).

### Wear time

Wrist-worn accelerometers were worn for an extra 1.2 days on average and 3h:25m (IQR: 1h:06m to 5h:46m) longer per day (Table 2).

### Processing algorithm

Total sedentary, light activity and MVPA time for hip-worn accelerometers was 960 minutes using the GGIR algorithm, compared to 601 using the hip algorithm, with a mean estimated difference of 321 minutes (5h:21m), based on days with valid data for both algorithms.

### Movement classification

Wrist-worn accelerometer estimates were higher than hip-worn for every movement behaviour except vigorous physical activity (Supplementary Table 3). Where daily measurements were available for the same pupils, the mean wrist-worn MVPA was 34.9 (95% confidence interval 28.0, 41.8) minutes higher.

Our linear regression model attributed around 30% of differences for each movement behaviour to wear time, ranging from 29% for vigorous activity to 40% for MVPA (**Table 3**). Differences attributable to the algorithm were more varied, and higher for sedentary (33%) and light activity (27%) than for MVPA (8%). Our model estimated that on average, 1h:41m per day of wrist-worn sedentary and 18m of wrist-worn moderate activity was classified as light activity by hip-worn accelerometers, while 4 minutes of hip-worn vigorous time was classified as moderate activity by wrist-worn accelerometers (Figure 1 & **Table 3**). Of the 34-minute difference in daily MVPA between wrist and hip accelerometers, our model estimated that 13 minutes (40%) was due to wrist accelerometers being worn longer, 3 minutes (8%) to differences in the algorithm, and 18 minutes (52%) to differences in movement classification.

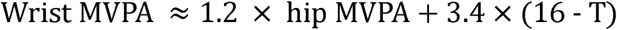

where T is the number of hours that hip accelerometer is worn, to a maximum of 16h (the typical GGIR estimated time awake). Note that this is indicative and there is large uncertainty especially for individual predictions. Table 4 applies this approximation to the B-PROACT1V study (19) hip accelerometers, which reported a mean weekday MVPA of 62.9 minutes, with 46% meeting physical activity guidelines. This corresponds to an estimated 95.2 minutes average weekday MVPA and 93% meeting guidelines, had wrist accelerometers been used.

**Figure 1.**
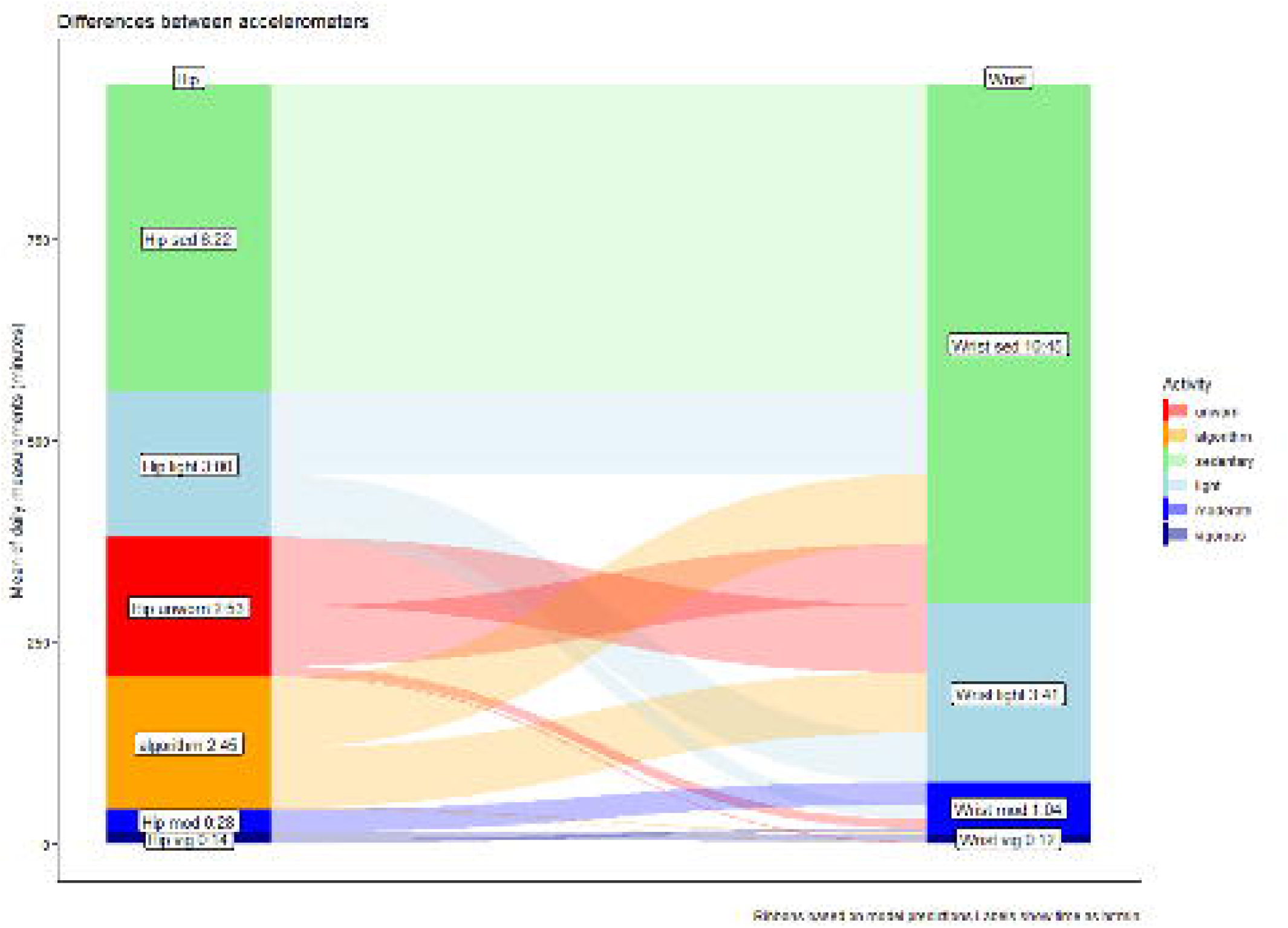
Differences between accelerometer movement behaviours. Unworn is difference in estimated wear time, “algorithm” is difference due to software processing.

**Table 3.** Modelled Differences in daily measurements for movement behaviours.

|  |  |  |  | Attributable to difference in movement classification |  |  |  |
|  | Difference, wrist - hip, h:m<sup>2</sup> | Attributable to wear time, h:m (%) | Attributable to algorithm, h:m (%) | h:m | from | h:m (%) | from |
|---|---|---|---|---|---|---|---|
| Vigorous | -0:02 | 0:02 (29%) | 0:00 (6%) | -0:04 (65) | Moderate |  |  |
| Moderate | 0:36 | 0:11 (32%) | 0:02 (6%) | 0:04 (13) | Vigorous | 0:18 (49%) | Light |
| MVPA<sup>*1*</sup> | 0:34 | 0:13 (40%) | 0:03 (8%) | 0:18 (52) | Light |  |  |
| Light | 0:41 | 1:25 (31%) | 1:15 (27%) | -1:41 (36) | Sedentary | -0:18 (6%) | Moderate |
| Sedentary | 4:23 | 1:14 (28%) | 1:28 (33%) | 1:41 (38) | Light |  |  |

<sup>*1*</sup> Moderate-to-vigorous physical activity
<sup>2</sup> hours:minutes

The Bland Altman plot of mean daily weekday MVPA suggested that wrist MVPA was proportional to hip MVPA, and that differences increased proportional to mean MVPA (Figure 2). We propose the following “rule of thumb”:

**Figure 2.**
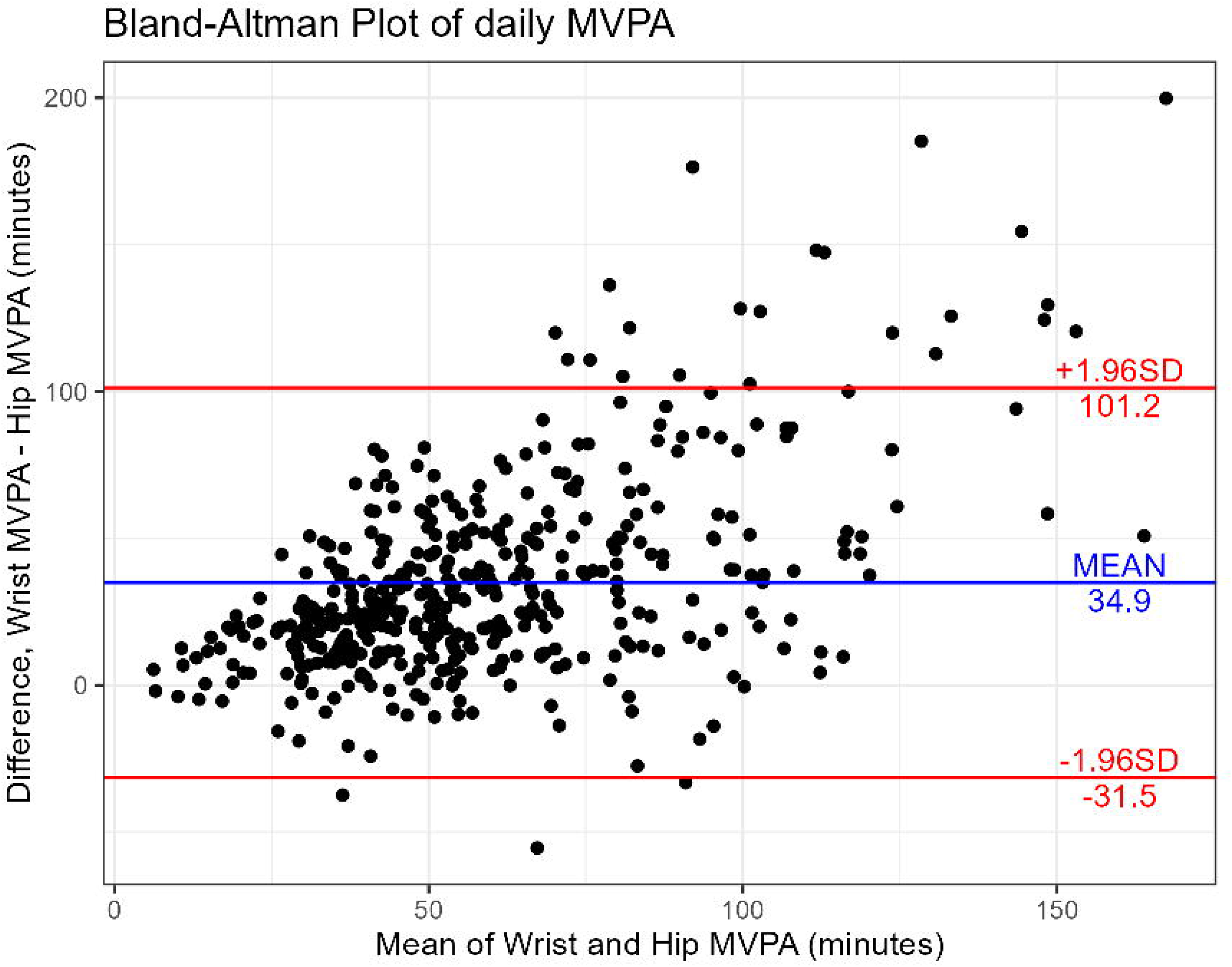
Bland Altman plot of average daily moderate to vigorous physical activity (MVPA) for hip and wrist-worn accelerometers. SD = standard deviation.

**Table 4.**
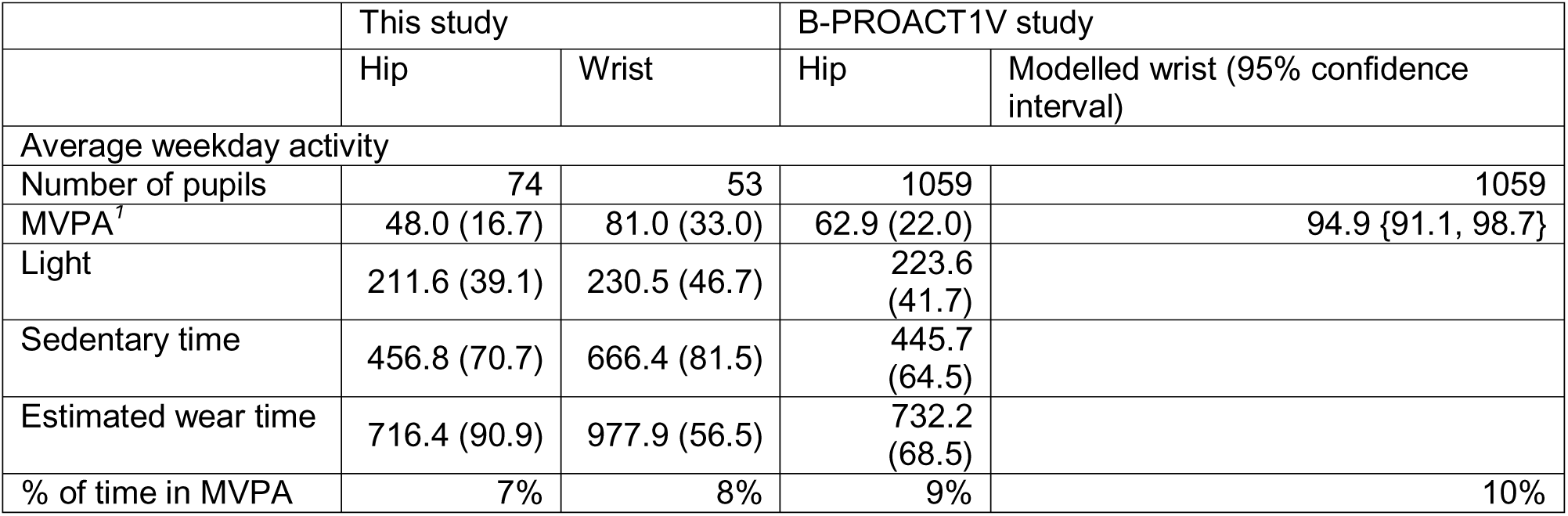
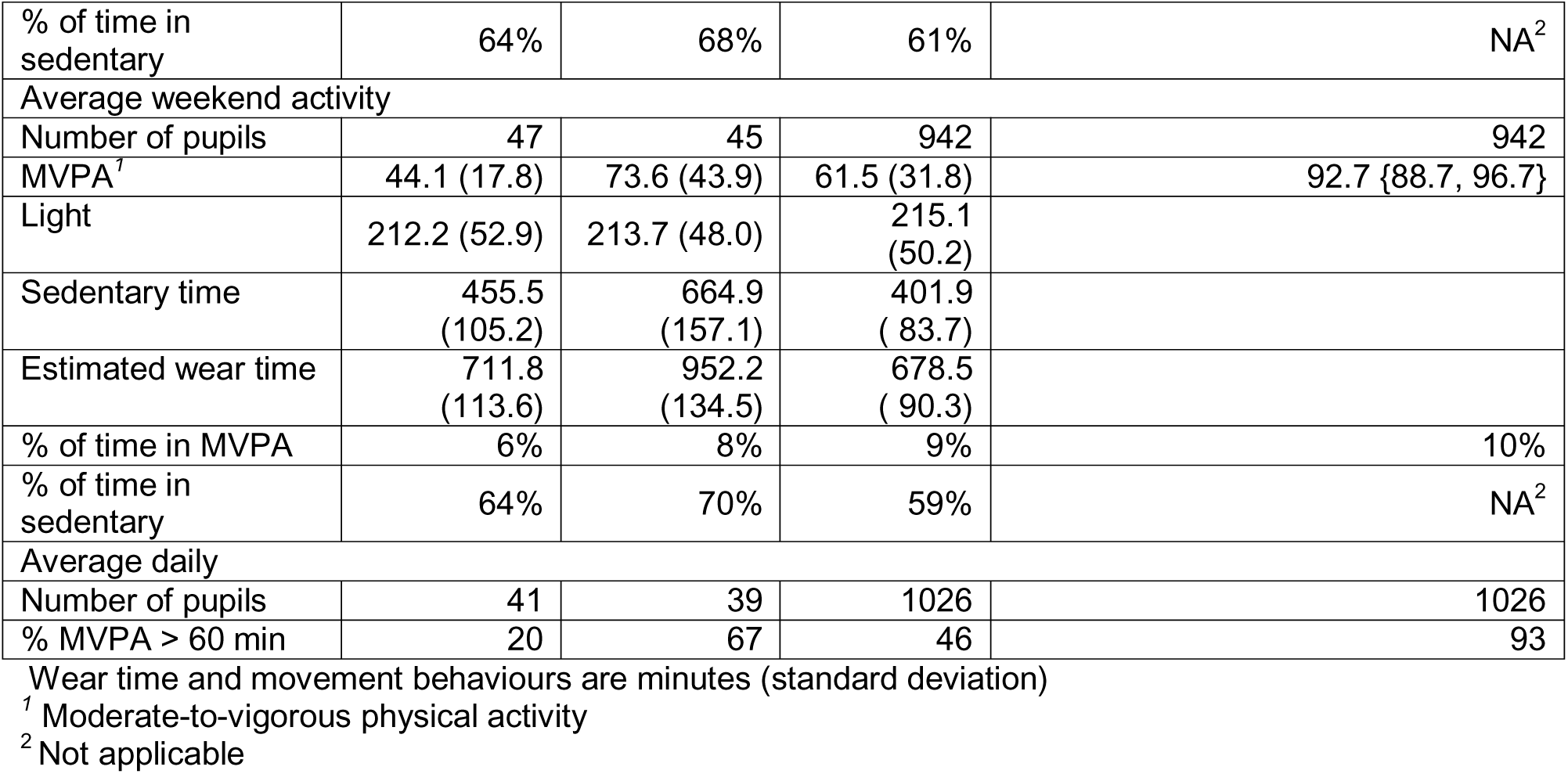
Comparison of movement behaviours with BPROACT1V study and modelled estimates for counterfactual if BPROACT1V had used wrist accelerometers with GGIR algorithm.

|  | This study |  | B-PROACT1V study |  |
|  | Hip | Wrist | Hip | Modelled wrist (95% confidence interval) |
|---|---|---|---|---|
| Average weekday activity |  |  |  |  |
| Number of pupils | 74 | 53 | 1059 | 1059 |
| MVPA<sup>*1*</sup> | 48.0 (16.7) | 81.0 (33.0) | 62.9 (22.0) | 94.9 {91.1, 98.7} |
| Light | 211.6 (39.1) | 230.5 (46.7) | 223.6 (41.7) |  |
| Sedentary time | 456.8 (70.7) | 666.4 (81.5) | 445.7 (64.5) |  |
| Estimated wear time | 716.4 (90.9) | 977.9 (56.5) | 732.2 (68.5) |  |
| % of time in MVPA | 7% | 8% | 9% | 10% |
| % of time in sedentary | 64% | 68% | 61% | NA<sup>2</sup> |
| Average weekend activity |  |  |  |  |
| Number of pupils | 47 | 45 | 942 | 942 |
| MVPA<sup>*1*</sup> | 44.1 (17.8) | 73.6 (43.9) | 61.5 (31.8) | 92.7 {88.7, 96.7} |
| Light | 212.2 (52.9) | 213.7 (48.0) | 215.1 (50.2) |  |
| Sedentary time | 455.5 (105.2) | 664.9 (157.1) | 401.9 ( 83.7) |  |
| Estimated wear time | 711.8 (113.6) | 952.2 (134.5) | 678.5 ( 90.3) |  |
| % of time in MVPA | 6% | 8% | 9% | 10% |
| % of time in sedentary | 64% | 70% | 59% | NA<sup>2</sup> |
| Average daily |  |  |  |  |
| Number of pupils | 41 | 39 | 1026 | 1026 |
| % MVPA > 60 min | 20 | 67 | 46 | 93 |

Wear time and movement behaviours are minutes (standard deviation)
<sup>*1*</sup> Moderate-to-vigorous physical activity
<sup>2</sup> Not applicable

## DISCUSSION

In this study, we compared physical activity estimates between wrist-worn Axivity and hip-worn Actigraph accelerometers among 8-10-year-old children in free-living conditions. Wrist-worn accelerometers were worn on average 3h:25m longer each day, generated 1.2 more days of valid measurement days and estimated on average 35 minutes more MVPA per day than hip-worn accelerometers, resulting in markedly different estimates of the percentage meeting physical activity guidelines (wrist-worn: 67%; hip-worn: 20%). Children preferred wrist-worn accelerometers, finding them easier to remember to wear (the protocol was to not remove them at night), and less likely to interfere with daily activities.

Differences in MVPA estimates arose from a combination of longer wear time (accounting for 40% of the difference), differences in processing algorithms (8%), and differences in how movement is classified (52%). Our proposed rule of thumb is that wrist-derived MVPA is approximately 20% higher than hip-derived MVPA plus an adjustment for the increased wear time (4.3 minutes for each additional hour up to 16h), although this should be used with caution. Together, our findings show that wrist-worn accelerometers offer practical advantages for data collection in children, but that physical activity estimates are not directly comparable. Our findings are consistent with a previous study that reported approximately 42 minutes/day higher MVPA and greater compliance from wrist- compared with hip-worn accelerometers in similar-aged children (10). In addition, 87% of children were found to meet the physical activity guidelines with wrist-worn versus only 19% with hip-worn accelerometers. While previous studies have largely described the magnitude of disagreement between accelerometers, our analyses provide insight into the mechanisms underpinning these differences. In particular, movement classification explained over half the observed discrepancy, supporting previous laboratory-based evidence that acceleration values differ systematically between wrist and hip wear locations and that classification accuracy may be lower for moderate-intensity activity versus sedentary/light and vigorous activity in children (33). These differences are substantially larger than those seen in adolescents, with smaller differences (average 3.54 min/per day) and stronger agreement between hip- and wrist-derived MVPA estimates (16). This may reflect developmental differences in activity patterns (34), as well as differences in processing methods and/or calibration approaches between studies.

### Implications for research and practice

These observed accelerometer differences are much greater than meaningful change needed for health benefits (24), and so our findings have important implications for physical activity surveillance and interpretation of guideline adherence estimates. We found the proportion of children classified as achieving MVPA guidelines was 47 percentage points higher for wrist-derived versus hip-derived estimates, consistent with previous studies (10). Such discrepancies suggest that methodological decisions relating to accelerometer wear location, processing algorithms and intensity thresholds can have a substantial influence on estimates of population physical activity. Consequently, apparent differences between studies, populations or time periods may reflect measurement protocols rather than true behavioural differences. This presents challenges for surveillance, evidence synthesis and the assessment of progress towards physical activity targets and reinforces calls for greater harmonisation of accelerometer methods and improved approaches for translating estimates between accelerometers and wear locations (11, 35).

The implications for intervention studies may be less important because changes in physical activity are typically assessed using the same accelerometer, protocol and processing decisions at baseline and follow-up (36, 37). Although absolute estimates may differ, systematic differences are likely to apply consistently across measurement occasions, reducing the impact on estimates of intervention effectiveness. Using our approximation, a meaningful effect size of 5 minutes for hip-worn accelerometers would be roughly equivalent to an effect size of 6 minutes for wrist-worn accelerometers. Nevertheless, caution remains necessary when comparing findings across studies or synthesising evidence from studies using different accelerometer protocols (11). Since wrist-worn accelerometers are consistently associated with greater wear compliance and acceptability among children (7, 8, 10, 33), they may provide practical advantages for intervention and cohort studies. However, researchers should carefully consider methodological differences when interpreting prevalence estimates, comparing studies or drawing conclusions about population physical activity levels.

### Strengths and Limitations

A key strength of this study was the concurrent collection of wrist- and hip-worn accelerometer data from the same children under free-living conditions, enabling direct comparison between wear locations while minimising between-participant variation. By applying multiple processing approaches, we identified the relative contributions of wear time, processing algorithms and movement classification to estimated differences in MVPA. The use of accelerometer protocols commonly applied in physical activity research enhances the relevance of our findings to intervention, cohort and surveillance studies.

Several limitations should be considered. The study included a relatively small sample from three schools in Southwest England, which may limit generalisability. Data collection occurred during a period of hot weather, although this is unlikely to have affected comparisons because both accelerometers were worn concurrently. We were also unable to further disentangle the specific mechanisms underlying the differences in movement behaviour. The proposed rule of thumb is indicative only and may not be generalisable to other age groups, accelerometers, wear protocols or processing approaches. In addition, although the child questionnaire was co-developed with school staff to maximise clarity and acceptability, it was not formally validated. Finally, as we did not measure energy expenditure, we were unable to determine which accelerometer location provided a more accurate estimate of physical activity.

## CONCLUSION

Wrist-worn accelerometers were associated with greater compliance and acceptability among 8-10-year-old children. Wrist-worn accelerometers produced substantially higher estimates of moderate-to-vigorous physical activity than hip-worn accelerometers in children, primarily due to differences in wear time and movement classification, suggesting that estimates derived from wrist and hip wear locations are not directly comparable. Differences in wear location, processing algorithms and intensity classification should therefore be carefully considered when comparing physical activity estimates across studies, populations and surveillance systems among children.

## Data Availability

All data produced in the present study will be made available at https://data.bris.ac.uk/data/ All data produced in the present study are available upon reasonable request to the authors

## ACKNOWLEDGEMENTS

We would like to thank the schools, pupils and their families who took part in the study. We would like to thank our public members for helping to inform the study materials. We would like to thank Loveth Osaghae, who provided fieldwork support for study preparations, data collection and data processing.

