## Supplementary Material for "The Wrist or the Hip? How Accelerometer Wear Location Affects Physical Activity Measurement in Children"

### **Supplementary Figure 1. Causal inference underpinning of data analysis. Directed Acyclic graph for estimated moderate or vigorous physical activity (MVPA)**

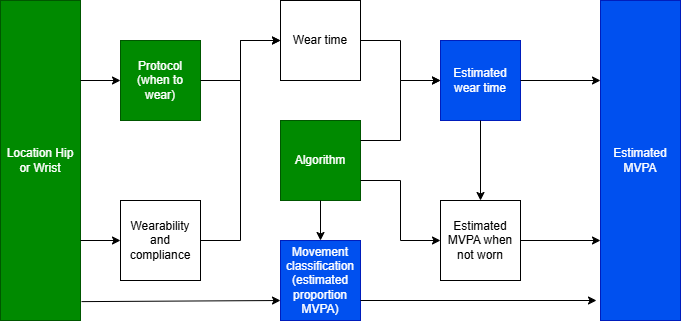
*Differences in estimates for MVPA caused by the location of accelerometers can be explained by a combination of wear time, algorithm and movement classification. Wear time is unknown, but by controlling for algorithm the estimated wear time becomes a proxy for actual wear time. By controlling for location of accelerometer other differences are due to the choice of algorithm. After accounting for wear time and algorithm the remaining differences are due to the impact of accelerometer location acting through movement classification.*

**Supplementary Table 1. Model variables used to attribute differences in movement behaviours**

| Independent variable – difference between Wrist (GGIR algorithm) and Hip (hip algorithm) | Wear compliance predictor | Algorithm predictor | Movement classification predictor |
| --- | --- | --- | --- |
| Vigorous PA | Wrist wear time using GGIR algorithm  – Hip wear time using GGIR algorithm | Hip TTA using GGIR algorithm  – Hip TTA using hip algorithm | $\frac{wrist vigorous}{wrist MVPA}- \frac{hip vigorous}{hip MVPA}$ |
| MVPA |  |  | $\frac{wrist MVPA}{wrist TPA}- \frac{hip MVPA}{hip TPA}$ |
| Total physical activity (TPA) |  |  | $\frac{wrist TPA}{wrist TTA}- \frac{hip TPA}{hip TTA}$ |
| Total time awake (TTA) |  |  | NA |
| TPA = MVPA + light physical activity, TTA = TPA + sedentary activity | | | |

#### **Differences in wear time**

To estimate differences in actual wear time, we calculated differences in estimated wear time when both accelerometers were processed using the GGIR algorithm, to remove any bias due to different algorithms estimating wear time differently.

##### **Differences between algorithms**

To calculate the differences attributable to the algorithms, we compared the total time spent in physical activity and sedentary using hip only data processed by each algorithm separately. By considering just hip measurements, we removed any bias due to wear time being different for hip and wrist accelerometers.

##### **Differences in movement classification**

Unlike differences due to wear time or algorithms, movement classification will not change the estimates for total daily activity. Instead, differences in movement classification will result in differences in the data composition, i.e. the proportion of the total daily activity spent in MVPA and other movement behaviours.

The predictor for movement classification was the difference in ratios of adjacent movement behaviours for hip and wrist accelerometers, using their respective algorithms. Thus, for MVPA the movement classification predictor was:

$$\frac{wrist MVPA}{wrist light PA+wrist MVPA}- \frac{hip MVPA}{hip light PA+hip MVPA}$$

We separately modelled successive cumulative movement behaviours, i.e. vigorous, MVPA, MVPA + light, MVPA + light + sedentary (individual model predictors are listed in the supplementary Table 3). Then, we calculated differences in individual movement behaviours by subtracting one model from another.

**Supplementary Table 2. Pupil demographic data**

|  | Number of pupils |
| --- | --- |
| Attend sport club | |
| No | 95 |
| Yes | 16 |
| Ethnicity | |
| White | 81 |
| Asian | 12 |
| Other | 11 |
| Black | 7 |
| Travel to school by foot or bike | |
| Yes | 73 |
| No | 38 |
| Parental education | |
| High | 72 |
| Low | 39 |
| Sex | |
| Boy | 59 |
| Girl | 51 |
| High parental education is degree level or higher.  Excluding missing values for sex. | |

**Supplementary Table 3. Differences in minutes of daily measurements of movement behaviours, excluding measurements only available from one accelerometer**

|  | Hip (hip algorithm) | | Wrist (GGIR) | | Difference, wrist - hip | |
| --- | --- | --- | --- | --- | --- | --- |
|  | mean | 95% CI*^1^* | mean | 95% CI*^1^* | mean | 95% CI*^1^* |
| Vigorous | 13.7 | {11.5, 15.8} | 11.6 | {9.4, 13.8} | -2.0 | {-4.0, -0.1} |
| Moderate | 28.2 | {25.2, 31.2} | 65.1 | {58.7, 71.5} | 36.9 | {31.2, 42.6} |
| MVPA*^2^* | 41.8 | {37.0, 46.7} | 76.7 | {68.6, 84.9} | 34.9 | {28.0, 41.8} |
| Light | 180.3 | {166.8, 193.8} | 226.6 | {213.4, 239.8} | 46.3 | {29.8, 62.8} |
| Sedentary | 382.3 | {353.8, 410.7} | 665.9 | {642.3, 689.6} | 283.7 | {250.5, 316.9} |
| *^1^* CI = confidence interval *^2^* Moderate or vigorous physical activity | | | | | | |
